# Cognitive functioning in mitochondrial diseases of adulthood – prevalence and natural history data from the German mitoREGISTRY

**DOI:** 10.64898/2026.12.18.26370852

**Authors:** Luisa Kaluza, Jennifer Nadal, Catherine N. Widmann, Maren Winkler, Boriana Büchner, Almut Bischoff, Leopold Zeng, Heinrich Sasse, Marcus Deschauer, Maike Dohrn, Jörg B. Schulz, Alexander Mensch, Laura Foerster, Friedemann Bender, Ludger Schöls, Jochen Schaefer, Karl Christian Knop, Markus Schuelke, Saskia Wortmann, the mitoNET Consortium, Thomas Klopstock, Cornelia Kornblum

## Abstract

Adult patients with mitochondrial diseases exhibit an impairment of mitochondrial energy metabolism. Accordingly, the majority of symptoms manifest in organs with high energy demands, including muscle and brain. Although muscle-related symptoms are relatively well described, brain involvement — particularly longitudinal changes in cognition — remains insufficiently characterised.

To address this critical gap, we analysed cognitive data from 721 patients enrolled between January 2009 and November 2023 in the German mitoREGISTRY with up to 13.7 years of follow-up (median(*IQR*)=1.26(0.0-4.77)). Longitudinal changes in cognitive functioning were assessed by means of processing speed (*Symbol Search Test,* SST), while estimated premorbid intelligence (*Mehrfachwahl-Wortschatz-Test*, MWT-B) served to characterize baseline cognition. Disease severity was acounted for with the Newcastle Mitochondrial Disease Adult Scale (NMDAS) total score. Patients were divided into subgroups according to i) their clinical diagnosis and ii) the underlying genetic defect.

Mean estimated premorbid intelligence levels were within the normal range in all subgroups. Most subgroups demonstrated an association of disease severity and cognitive function, yet no change in processing speed in the observed time frame. As an exception, patients with pathogenic single mtDNA deletions, pathogenic mtDNA single nucleotide variants (not further specified), and patients with an Autosomal Dominant Optic Atrophy (ADOA) or Leber Hereditary Optic Neuropathy (LHON) phenotype demonstrated an acceleration in processing speed over time (Time:*b*=1.32, *SE*=0.51 95%CI[0.31 2.33]; *b*=2.47, *SE*=0.47 95%CI[1.54 3.39]; *b*=1.70, *SE*=0.60 95%CI[0.50 2.91]), potentially reflecting more favourable cognitive trajectories, that were, however, modulated by disease severity (Time×NMDAS:*b*=-0.05, *SE*=0.02 95%CI[-0.09 -0.01]; *b*=-0.07, *SE*=0.02 95%CI[-0.11 -0.04]; *b*=-0.19, *SE*=0.09 95%CI[-0.38 -<0.00]). Notably, patients with Sensory Ataxic Neuropathy, Dysarthria, and Ophthalmoparesis (SANDO), Mitochondrial Recessive Ataxia Syndrome (MIRAS), and Spinocerebellar Ataxia with Epilepsy (SCAE) demonstrated no association between disease severity and cognitive performance (NMDAS:*b*=-0.21, *SE*=0.14 95%CI[-0.49 0.06], Time×NMDAS:*b*=-0.01, *SE*=0.02 95%CI[-0.05 0.03]), despite a reduced processing speed at baseline (*M*_SSTPercentile_±*SD*_SSTPercentile_:13.83±21.51) and an increase in disease severity (NMDAS) over time (Time:*b*=1.73, *SE*=0.16 95%CI[1.42 2.04]).

Our systematic data from a large cohort of patients support previous early evidence that cognitive function is associated with disease severity in many patients with mitochondrial diseases. However, our results may inform future upcoming therapy studies (e.g., for *POLG*-related disorders) to carefully monitor cognitive deficits that potentially evolve independent of overall disease progression.

## Introduction

Mitochondrial diseases arise from genetic alterations in either mitochondrial (mtDNA) or nuclear DNA and give rise to clinically heterogeneous phenotypes. One major mitochondrial function is the generation of cellular energy by oxidative phosphorylation (OXPHOS) (Mitchell, 1961). Accordingly, organs with high energy demands, such as skeletal muscle and the brain, are typically the most severely affected in mitochondrial diseases (Klopstock et al., 2021). Emerging interventional clinical trials in mitochondrial diseases are assessing treatment effects (Almannai et al., 2020; Ball et al., 2025) with only some including cognitive outcomes (Smeitink et al., 2025). While cognitive involvement in mitochondrial diseases has clearly been demonstrated (Moore et al., 2020), there is a paucity of systematic research on cognition and its association with disease severity, making it difficult to define meaningful clinical trial outcome measures. To date, most studies assessing cognition in mitochondrial disease report small sample sizes (for review see: Klein et al., 2021). The largest cohort for a single clinical phenotype has focused on the clinical syndrome of mitochondrial encephalomyopathy with lactic acidosis and stroke-like episodes (MELAS) (Kaufmann et al., 2009). Smaller studies have been conducted in phenotypes such as mitochondrial spinocerebellar ataxia and epilepsy (SCAE), (Chronic) Progressive External Ophthalmoplegia ((C)PEO), Kearns–Sayre Syndrome (KSS), and Myoclonic Epilepsy with Ragged Red Fibers (MERRF) (Bosbach et al., 2003; Gramstad et al., 2009; Kaufmann et al., 2004; Turconi et al., 1999). Previous studies have described an association of disease severity with cognitive dysfunction in mitochondrial diseases (Inczedy-Farkas et al., 2014; Kraya et al., 2019; Moore et al., 2019). However, for most phenotypes sample sizes are too small to draw meaningful conclusions. Systematic evaluations of cognition are further constrained by the complex and overlapping landscape of mitochondrial disease phenotypes and the underlying genetic alterations (Ratnaike et al., 2026). In summary, while cognitive dysfunctions have been closely linked to mitochondrial diseases (Moore et al., 2020), large-scale studies investigating cognition and its association with disease severity are lacking for most phenotypes.

Another major gap in current knowledge is the scarcity of large-scale, systematic, longitudinal studies tracking cognitive trajectories in adult patients with mitochondrial diseases (Klein et al., 2021), which limits our understanding of cognitive course over time. Among other distinct cognitive functions, processing speed has been demonstrated to be affected in mitochondrial diseases (Bosbach et al., 2003; Inczedy-Farkas et al., 2014; Moore et al., 2020, 2019). Processing speed represents a fundamental dimension of cognition and is highly sensitive to cerebral dysfunction (Kail and Salthouse, 1994; Li et al., 2024). It is associated with critical daily functions (Wadley et al., 2020) and represents a sensitive indicator of both acute and progressive changes (Falla et al., 2021; Haran et al., 2025). In addition, processing speed can easily be assessed using the Symbol Search Test (SST) (Jacobs and Petermann, 2007; Wechsler, 1997) making it a suitable marker to assess cognitive changes in mitochondrial disease patients over time. In addition to cognitive trajectories observed over time, estimated premorbid intelligence level provides important information about an individual’s baseline intellectual ability prior to disease onset and is supported by distributed cortical networks resilient to focal or diffuse injury (Crawford et al., 2001; Lehrl, 2005; Wechsler, 2001). Premorbid intelligence levels can be estimated by the Mehrfachwahl-Wortschatz-Test (MWT-B). To conclude, premorbid intelligence level allows the evaluation of lifelong intellectual capacity, whereas processing speed can be used to assess disease-related cognitive decline over time.

To address the lack of systematic data from large-scale studies on cognition in mitochondrial diseases, the present study uses data from the German mitoREGISTRY, a national multicentre database established within the German Network for mitochondrial disorders (mitoNET). The registry provides a standardised framework for natural history assessments of patients with mitochondrial diseases and includes the assessment of processing speed (SST) and estimated premorbid intelligence (MWT-B). The study provides detailed baseline characteristics of our large cohort of adults with confirmed mitochondrial diseases including data on clinical phenotype and genetic alterations, disease severity (Newcastle Mitochondrial Disease Adult Scale (Schaefer et al., 2006)), premorbid verbal intelligence and processing speed. In addition, we systematically evaluated longitudinal changes in processing speed in relation to disease severity. Patients were categorised into nine clinically defined subgroups according to their predominant clinical phenotype, and into seven genetically defined subgroups according to the underlying genetic defect. Thus, our systematic data from a large cohort of patients enable a comprehensive evaluation across the landscape of well-characterised mitochondrial diseases.

## Methods

### Patient enrollment

Data were obtained from the German mitoREGISTRY, a national multicentre database established within mitoNET, a translational research network focused on mitochondrial diseases. mitoNET was funded by the German Federal Ministry of Education and Research (BMBF) from 2009 to 2015 and from 2019 to 2023. The mitoREGISTRY has since been expanded into a global registry within the international project GENOMIT, a collaborative consortium of 16 national and international scientific institutions (https://www.genomit.eu/work-packages/genomit-5/index.html). GENOMIT is funded by the European Joint Programme on Rare Diseases (EJP RD).

The registry provides standardised natural history data, including clinical, biochemical, and genetic information. Patients were examined by an experienced clinician in the field using the Newcastle Mitochondrial Disease Adult Scale (NMDAS; Schaefer et al., 2006) to assess disease severity. Data were entered into the secure, web-based mitoREGISTRY platform together with biochemical and genetic reports.

We obtained data from 774 patients (≥17years) enrolled in the German mitoREGISTRY between January 2009 and November 2023 across 16 centres in Germany and Austria, for whom results from the MWT-B, the SST, or both cognitive assessments were available. Longitudinal assessments of patients were conducted at variable time intervals per patient, each visit of each patient is referred to as time point. Details of patient inclusion and exclusion are shown in Figure 1. The study was conducted according to the Declaration of Helsinki and ethical approval was obtained from the relevant Ethics Committees at all participating study sites (Munich (main site): 182-09; Bonn: 186/09 and 216/23-EP). Patients provided written informed consent prior to participation/inclusion.

**Figure 1:**
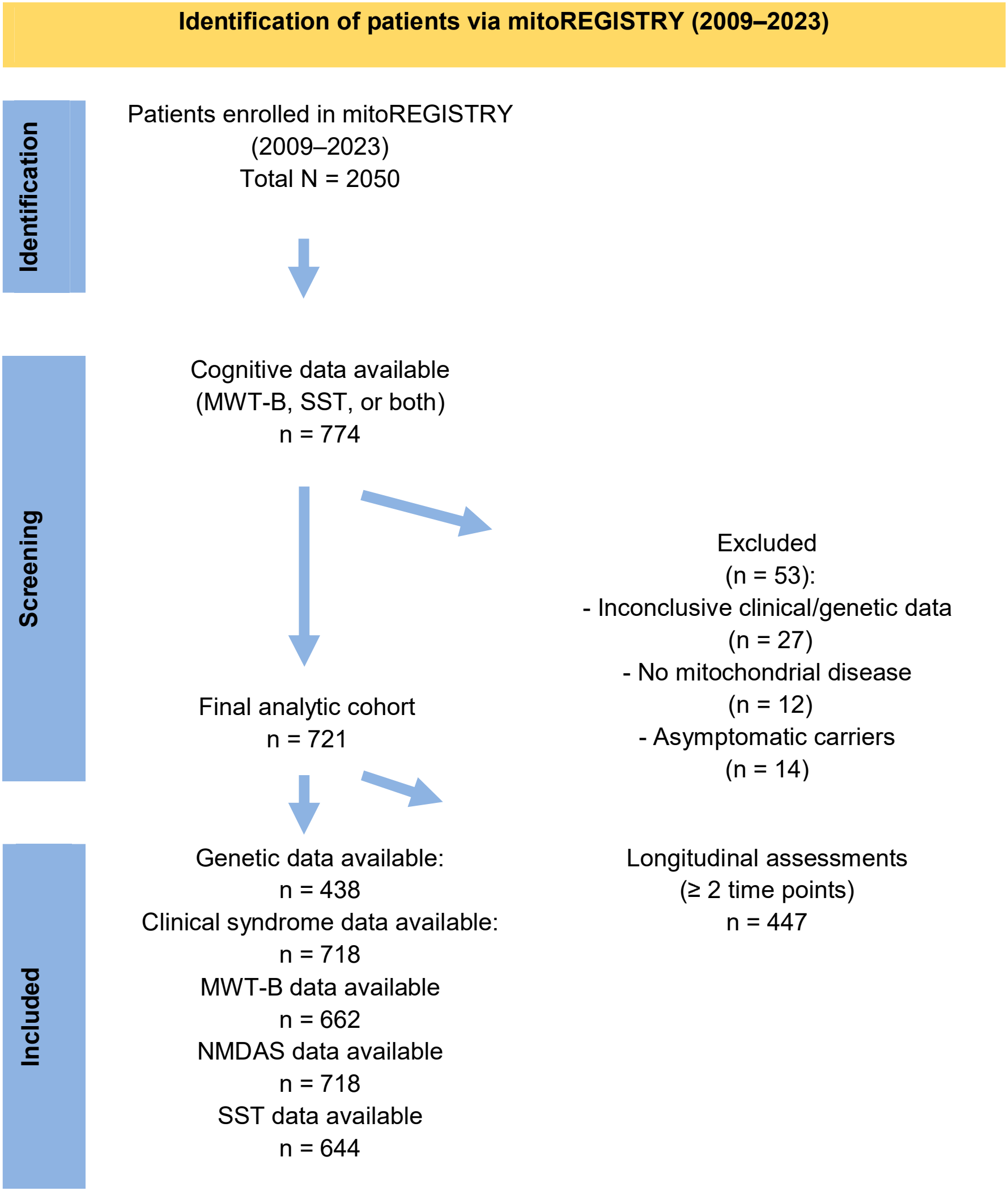
Flowchart of patient selection. Between 2009 and 2023, 2050 patients were enrolled across 16 German and Austrian centres. Cognitive data (MWT-B and/or SST) were available for 774 patients, including 447 with longitudinal assessments (≥ 2 time points).

### Clinical and cognitive scores

To evaluate disease severity, the sum score of all three sections of the NMDAS (anamnestic current function, system-specific involvement, and current clinical assessment; higher scores indicating greater impairment (0-145)), has been used within the mitoREGISTRY (Schaefer et al., 2006). Where possible, missing items of the NMDAS sum score were imputed (n = 874 time points) using the mean of the respective section. Following imputation, the NMDAS sum score was available for 2,070 out of 2,076 time points.

The third section of the NMDAS comprises evaluation of cognitive involvement (item 3.10.). In the version used within the mitoREGISTRY, cognitive involvement was assessed using two tests: the Symbol Search Test (SST, 0-60, higher scores indicating faster processing) from the Wechsler Adult Intelligence Scale –Third Edition (Jacobs and Petermann, 2007; Wechsler, 1997) and the Mehrfachwahl-Wortschatz-Test (MWT-B) (Lehrl, 2005). Since the original English version of the NMDAS includes an additional test (Speed of Comprehension Test), the cognitive item within the NMDAS was only scored using the test results, if the combined percentage of correct answers was _≥_ 100 (i.e., normal scoring). If the combined percentage of correct answers was < 100 (n = 166 time points) or if at least one of the two cognitive tests was missing (n = 1054 time points), item 3.10 was either estimated by the clinician (n = 797 time points) or imputed using the mean of the respective section (n = 423 time points). We used the MWT-B and SST test results themselves to evaluate cognition. MWT-B and SST provide complementary indices of cognitive function, capturing trait-like verbal knowledge (MWT-B) and state-sensitive processing efficiency (SST). Percent correct scores were converted into percentiles for the SST and into norm-based IQ scores for the MWT-B to evaluate baseline characteristics.

### Clinical and genetic categories

For the subgroup analysis, patients were grouped according to their primary clinical diagnosis into nine categories (see Tables 1). The category “other mitochondrial syndromes” included 14 different primary clinical diagnosis, for more details see SITable 1.

**Table 1:**
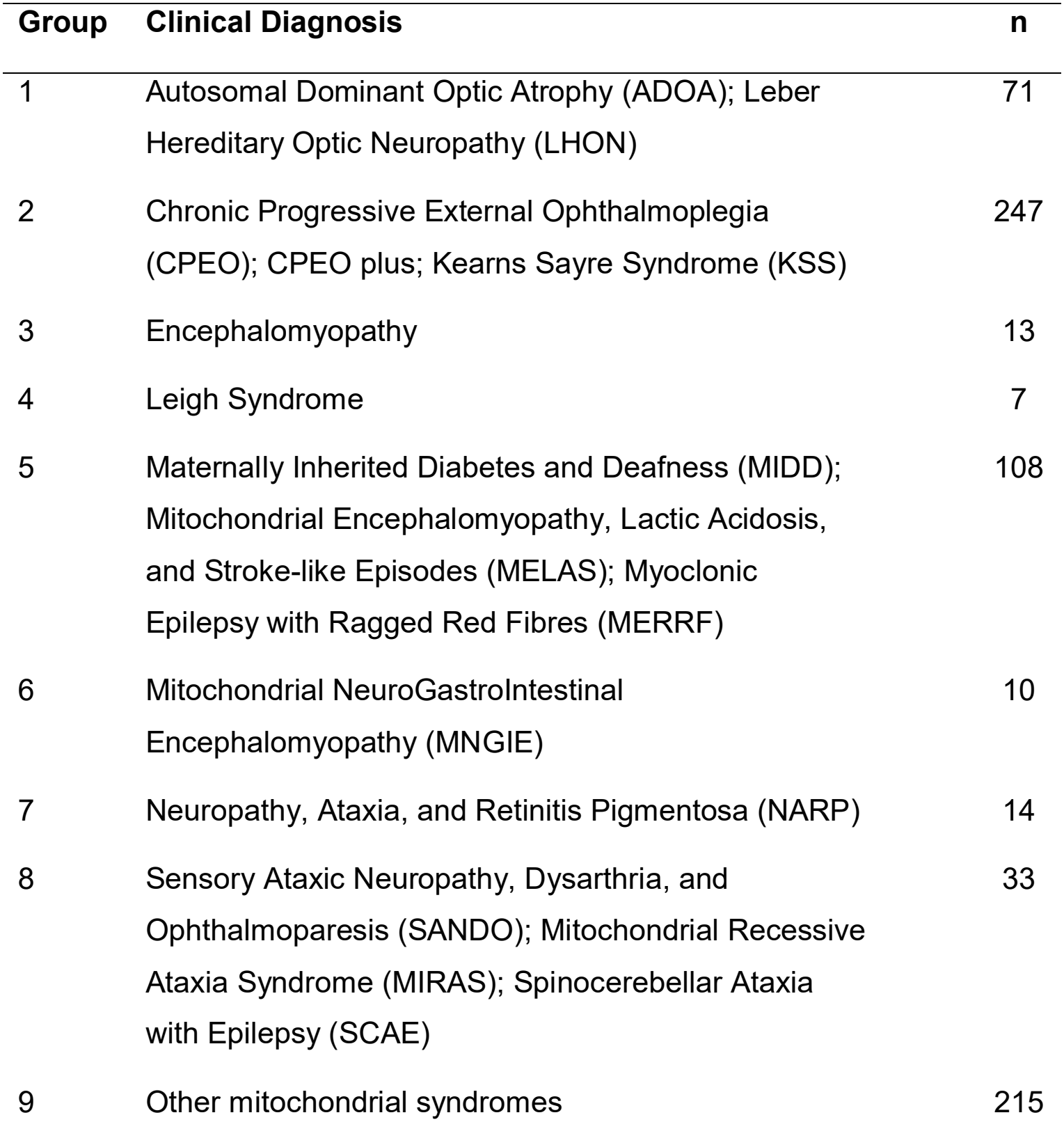
Clinical categories used for the subgroup analysis.

In addition to clinical categories, patients were grouped according to underlying genetic changes and associated clinical syndromes or associated gene function into seven categories (see Table 2).

**Table 2:**
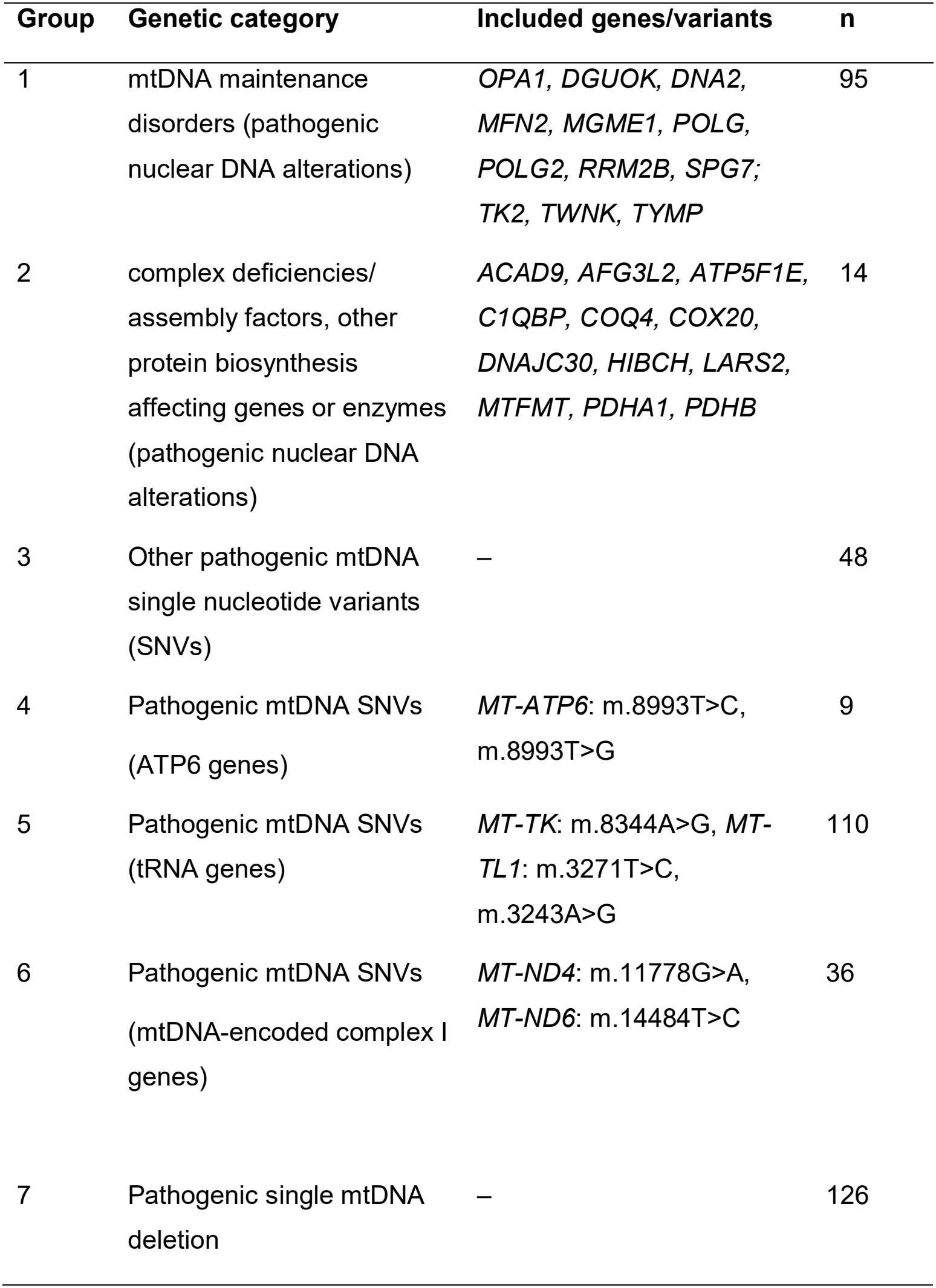
Genetic categories used for the subgroup analysis.

| **Group** | **Genetic category** | **Included genes/variants** | **n** |
|---|---|---|---|
| 1 | mtDNA maintenance disorders (pathogenic nuclear DNA alterations) | *OPA1, DGUOK, DNA2, MFN2, MGME1, POLG, POLG2, RRM2B, SPG7; TK2, TWNK, TYMP* | 95 |
| 2 | complex deficiencies/ assembly factors, other protein biosynthesis affecting genes or enzymes (pathogenic nuclear DNA alterations) | *ACAD9, AFG3L2, ATP5F1E, C1QBP, COQ4, COX20, DNAJC30, HIBCH, LARS2, MTFMT, PDHA1, PDHB* | 14 |
| 3 | Other pathogenic mtDNA single nucleotide variants (SNVs) | – | 48 |
| 4 | Pathogenic mtDNA SNVs<br>(ATP6 genes) | *MT-ATP6*: m.8993T>C, m.8993T>G | 9 |
| 5 | Pathogenic mtDNA SNVs (tRNA genes) | *MT-TK*: m.8344A>G, *MT-TL1*: m.3271T>C, m.3243A>G | 110 |
| 6 | Pathogenic mtDNA SNVs<br>(mtDNA-encoded complex I genes) | *MT-ND4*: m.11778G>A, *MT-ND6*: m.14484T>C | 36 |
| 7 | Pathogenic single mtDNA deletion | – | 126 |

### Statistical analysis

Statistical analyses were performed using R (version 4.5.0) and IBM Statistic (version 29.0.2.0). Normal distribution of the data was assessed by visual inspection of Q-Q plots. Normally distributed parameters were summarised using means and standard deviations, otherwise, medians and interquartile ranges were used. Categorial data were summarised using counts and percentages. Linear mixed-effects models with random intercepts were used to assess within-subject changes over time in processing speed (SST, % correct) and clinical severity (NMDAS sum score) across repeated measurements. This approach allows the inclusion of participants with incomplete follow-up data. The model (M1) included Time (follow-up-time in years) as fixed effect. To investigate sex differences, sex was included as a binary variable.

Thus, the model (M2) yielded the predictors Time (representing the developmental trajectory in males), Female (capturing baseline differences between females and males), and the interaction term Female × Time (indicating differences in developmental change for females relative to males). The relationship between disease severity and processing speed was analyzed by including the NMDAS sum score, Time, and their respective interaction (Time × NMDAS) as fixed effects in the model M3, with processing speed (SST, % correct) specified as the dependent variable. Model estimates (*b*) are reported with standard error (*SE*) and 95% confidence Intervals (CI).

## Results

### Baseline characteristics

Cross-tabulation confirmed the consistency of the clinical and genetic data (See SI, SITable 2). Patients were followed up for up to 13.7 years (median (*IQR*) = 1.26 (0.0 -4.77)) with up to 13 follow-up visits (median (*IQR*) = 1 (0 -3) with a mean interval of 1.54 (*SD* = 1.16) years between each visit (Fig. 2).

**Figure 2:**
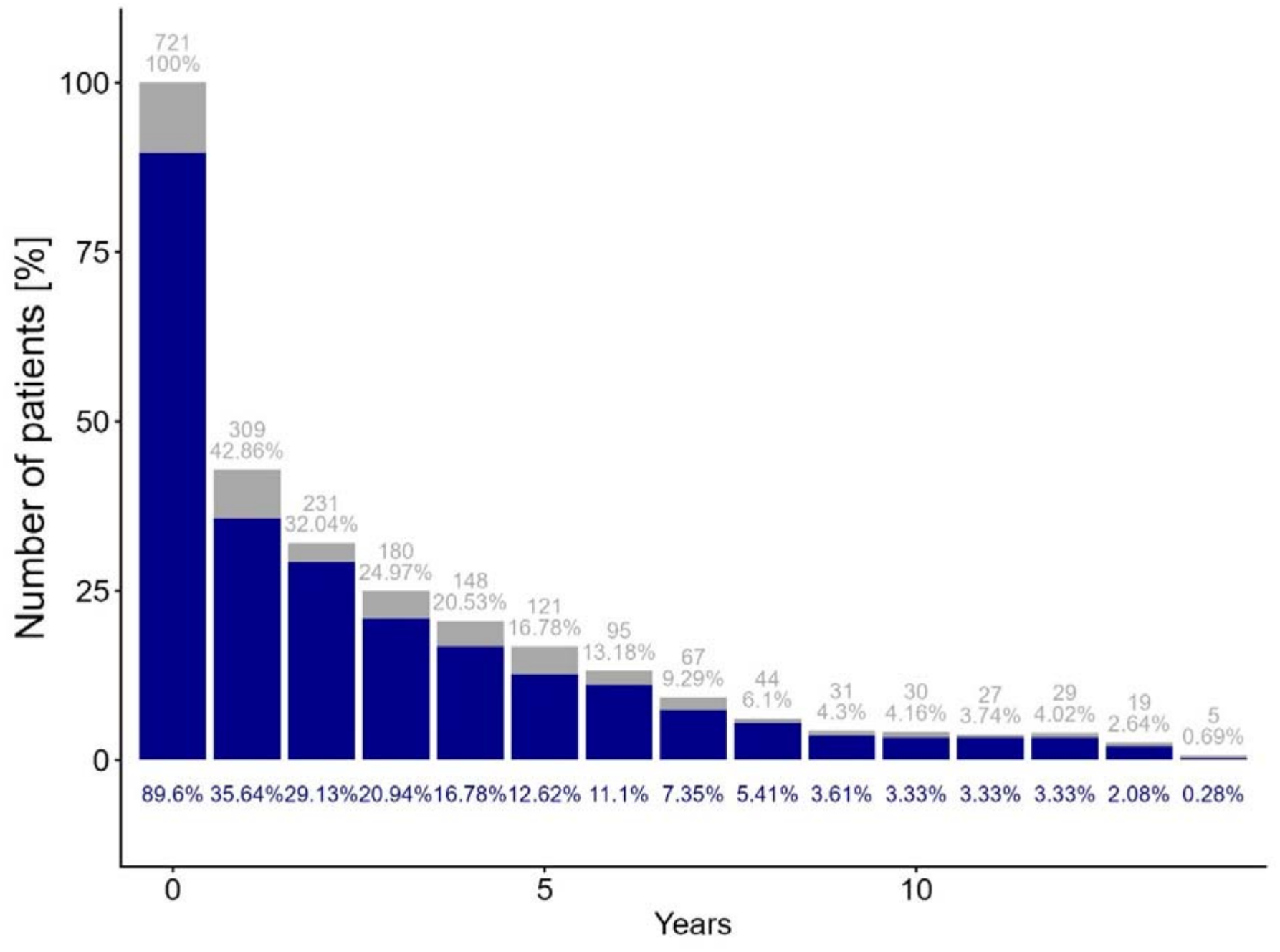
Patient Follow up. Patients were followed for up to 13.7 years (median (*IQR*) = 1.26 (0.0 -4.77)) with up to 13 follow-up visits (median (*IQR*) = 1 (0 -3) with a mean interval of 1.54 (*SD* = 1.16) years between each visit. Percent of patients with available SST for each visit are indicated in dark blue.

Demographics and baseline characteristics are displayed in Table 2 and 3. Overall, the cohort showed an approximately equal sex distribution, however, some of the smaller clinical or genetic subgroups showed sex imbalances. Among the clinical subgroups, patients with the clinical syndrome CPEO/CPEO plus or Kearns-Sayre-Syndrome (KSS) were the oldest on average (*M*±*SD*=47.9±15.53y) and patients with MNGIE were the youngest (*M*±*SD*=27.30±6.73y). Among the genetic subgroups patients with single mtDNA deletions were the oldest on average (*M*±*SD*=43.56±14.59y) and patients with genetic alterations in complex deficiencies, assembly factors or other protein biosynthesis affecting genes were the youngest (*M*±*SD*=26.71±12.54y). Disease severity, as indexed by NMDAS total scores, was greatest among SANDO/MIRAS/SCAE patients in the clinical subgroups and among those with mtDNA maintenance disorders in the genetic subgroups. By contrast, patients with pathogenic sequence variants in mtDNA-encoded complex I genes /patients with ADOA/LHON showed the lowest disease burden.

At baseline, patients with CPEO/CPEO plus/KSS, other mitochondrial syndromes, and patients with single mtDNA deletions demonstrated the highest mean SST scores, whereas patients with SANDO/MIRAS/SCAE and Leigh Syndrome had the lowest scores. The latter were also below the normative range (16th –84th percentile).

Mean premorbid intelligence (MWT-B) was within the normal range (115-85) across all subgroups and did not differ by sex (SITable 3).

**Table 2:** Demographics and baseline characteristics split by clinical phenotype.

|  | **Total<br>(N=721)** | **ADOA<br>Lhon<br>(N=71)** | **CPEO<br>CPEO plus<br>KSS<br>(N=247)** | **Encephalomyopathy<br>(N=13)** | **Leigh Syndrome<br>(N=7)** | **MELAS<br>MERRF<br>MIDD<br>(N=108)** | **MNGIE<br>(N=10)** | **NARP<br>(N=14)** | **SANDO<br>MIRAS<br>SCAE<br>(N=33)** | **other mito-chondrial syndromes<br>(N=215)** | **Missing<br>(N=3)** |
|---|---|---|---|---|---|---|---|---|---|---|---|
| **Female** |  |  |  |  |  |  |  |  |  |  |  |
| N(%) | 386 (53.5%) | 22 (31.0%) | 139 (56.3%) | 7 (53.8%) | 2 (28.6%) | 71 (65.7%) | 3 (30.0%) | 11 (78.6%) | 15 (45.5%) | 113 (52.6%) | 3 (100.0%) |
| **Age (years)** |  |  |  |  |  |  |  |  |  |  |  |
| Mean (SD) | 44.61 (± 15.76) | 33.63 (± 12.12) | 47.90 (± 15.53) | 39.08 (± 13.71) | 30.71 (± 10.23) | 44.21 (± 13.43) | 27.30 (± 6.73) | 35.86 (± 17.57) | 43.09 (± 12.57) | 46.95 (± 16.62) | 51.67 (± 0.58) |
| **SST (PR)** |  |  |  |  |  |  |  |  |  |  |  |
| Mean (SD) | 35.03 (± 30.58) | 37.58 (± 27.79) | 39.45 (± 29.75) | 21.10 (± 35.82) | 7.29 (± 8.62) | 26.47 (± 26.50) | 21.00 (± 25.08) | 27.36 (± 35.11) | 13.83 (± 21.51) | 39.79 (± 32.73) | 45.67 (± 7.51) |
| Missing | 77 (10.7%) | 23 (32.4%) | 21 (8.5%) | 3 (23.1%) | 0 (0%) | 7 (6.5%) | 0 (0%) | 0 (0%) | 3 (9.1%) | 20 (9.3%) | 0 (0%) |
| **MWTB (IQ)** |  |  |  |  |  |  |  |  |  |  |  |
| Mean (SD) | 106.01 (± 14.98) | 104.37 (± 12.80) | 108.05 (± 15.53) | 105.82 (± 13.98) | 92.40 (± 5.41) | 103.86 (± 15.04) | 95.75 (± 9.05) | 100.86 (± 15.31) | 102.80 (± 10.32) | 106.63 (± 15.40) | 120.00 (± 3.46) |
| Missing | 59 (8.2%) | 14 (19.7%) | 18 (7.3%) | 2 (15.4%) | 2 (28.6%) | 5 (4.6%) | 2 (20.0%) | 0 (0%) | 3 (9.1%) | 13 (6.0%) | 0 (0%) |
| **NNMDAS** |  |  |  |  |  |  |  |  |  |  |  |
| Mean (SD) | 18.76 (± 12.48) | 8.24 (± 5.83) | 19.87 (± 10.78) | 25.02 (± 11.49) | 27.62 (± 13.71) | 19.36 (± 11.29) | 25.45 (± 10.52) | 18.06 (± 10.36) | 32.94 (± 16.42) | 17.68 (± 13.10) | 8.46 (± 5.84) |
| Missing | 3 (0.4%) | 0 (0%) | 1 (0.4%) | 0 (0%) | 0 (0%) | 0 (0%) | 0 (0%) | 0 (0%) | 0 (0%) | 2 (0.9%) | 0 (0%) |

**Table 3:** Demographics and baseline characteristics split by genotype.

|  | **Total<br>(N=721)** | **mtDNA main-tenance disorders<br>(N=95)** | **complex deficiencies, assembly factors, other protein biosynthesis affecting genes<br>(N=14)** | **other mtDNA SNVs<br>(N=48)** | **MT-ATP6<br>(N=9)** | **mt-tRNA genes<br>(N=110)** | **mtDNA-encoded complex I genes<br>(N=36)** | **single mtDNA deletion<br>(N=126)** | **Missing<br>(N=283)** |
|---|---|---|---|---|---|---|---|---|---|
| **Female** |  |  |  |  |  |  |  |  |  |
| N(%) | 386 (53.5%) | 50 (52.6%) | 6 (42.9%) | 29 (60.4%) | 8 (88.9%) | 69 (62.7%) | 11 (30.6%) | 74 (58.7%) | 139 (49.1%) |
| **Age (years)** |  |  |  |  |  |  |  |  |  |
| Mean (SD) | 44.61 (± 15.76) | 42.95 (± 15.54) | 26.71 (± 12.54) | 40.35 (± 14.43) | 34.67 (± 19.78) | 42.65 (± 12.80) | 33.22 (± 11.48) | 43.56 (± 14.59) | 49.77 (± 16.07) |
| **SST (PR)** |  |  |  |  |  |  |  |  |  |
| Mean (SD) | 35.03 (± 30.58) | 25.10 (± 28.41) | 23.15 (± 36.97) | 32.42 (± 31.38) | 35.11 (± 40.93) | 24.97 (± 26.14) | 31.50 (± 23.45) | 40.60 (± 29.91) | 40.82 (± 31.07) |
| Missing | 77 (10.7%) | 13 (13.7%) | 1 (7.1%) | 5 (10.4%) | 0 (0%) | 10 (9.1%) | 16 (44.4%) | 9 (7.1%) | 23 (8.1%) |
| **MWTB (IQ)** |  |  |  |  |  |  |  |  |  |
| Mean (SD) | 106.01 (± 14.98) | 102.06 (± 13.88) | 91.80 (± 9.00) | 104.71 (± 13.34) | 100.22 (± 15.72) | 104.00 (± 14.15) | 104.27 (± 13.02) | 109.35 (± 14.83) | 107.74 (± 15.65) |
| Missing | 59 (8.2%) | 6 (6.3%) | 4 (28.6%) | 6 (12.5%) | 0 (0%) | 7 (6.4%) | 10 (27.8%) | 9 (7.1%) | 17 (6.0%) |
| **NNMDAS** |  |  |  |  |  |  |  |  |  |
| Mean (SD) | 18.76 (± 12.48) | 23.70 (± 14.15) | 18.74 (± 14.00) | 16.25 (± 11.59) | 22.32 (± 17.34) | 18.27 (± 10.61) | 7.84 (± 5.35) | 19.12 (± 11.05) | 18.86 (± 12.84) |
| Missing | 3 (0.4%) | 2 (2.1%) | 0 (0%) | 1 (2.1%) | 0 (0%) | 0 (0%) | 0 (0%) | 0 (0%) | 0 (0%) |

### Longitudinal data analysis

Across the cohort, disease severity (NMDAS) increased over time, indicating progressive clinical impairment (M1: *b* = 0.84, *SE* = 0.05, 95%CI [0.75, 0.94]). There was no baseline difference between male and female patients (M2: Female: *b* = 1.58, *SE* = 0.98, 95%CI [-0.34, 3.49]). While both male and female patients showed this upward trend, female patients presented slightly higher rates of progression (Time: *b* = 0.66, *SE* = 0.08, 95%CI [0.51, 0.81]; Female × Time: *b* = 0.31, *SE* = 0.10, 95%CI [0.11, 0.50]; Fig. 3A).

**Figure 3:**
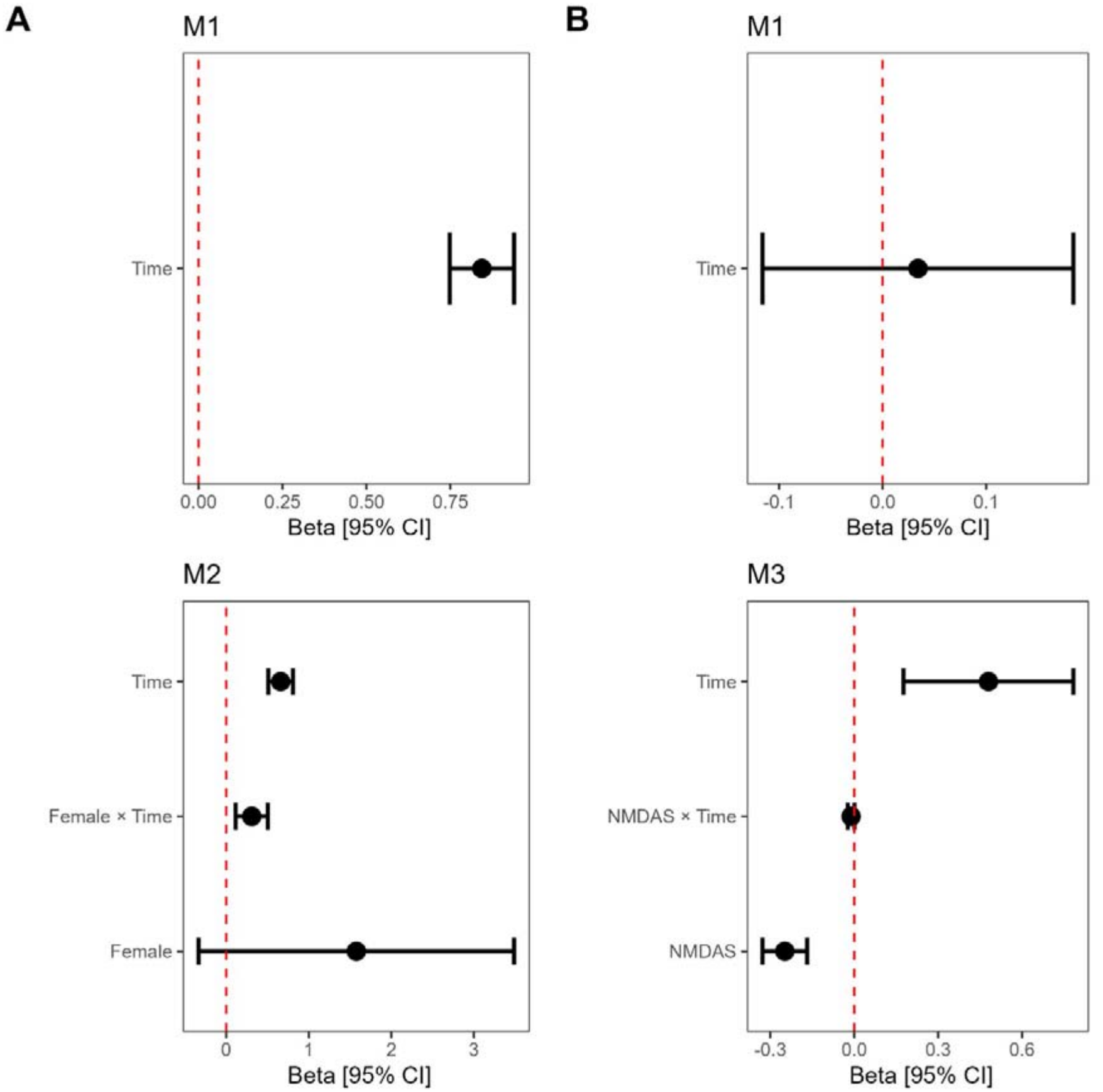
NMDAS and SST over time. A: Disease severity (NMDAS sum score) increased over time across the cohort (M1). There was no baseline difference between male and female patients, but female patients presented slightly higher rates of progression (M2). B: Processing speed remained stable over time in the overall patient cohort (M1). When accounting for disease severity (M3), processing speed increased over time. Higher disease severity was associated with slower processing speed. There was no relevant interaction, thus the effect of disease severity on processing speed did not change over time.

Processing speed (SST scores) remained largely stable over time in the overall cohort, showing no relevant longitudinal change (M1: *b* = 0.03, *SE* = 0.08, 95%CI [-0.12, 0.18]), and no relevant sex differences, (M2: for model output see SITable 4). As the inclusion of sex did not improve model fit, it was excluded from further analyses. To assess the association with disease severity, the NMDAS sum score and its interaction with time were included as predictors in the model. When accounting for disease severity, processing speed increased over time (M3: *b* = 0.48, *SE* = 0.15, 95%CI [0.18, 0.78]) and higher disease severity was associated with slower processing speed (NMDAS: *b* = -0.25, *SE* = 0.04, 95%CI [-0.33, -0.17]). There was no evidence that this association changed over time (NMDAS x Time: *b* = -0.01, *SE* = 0.01, 95%CI [-0.02, 0.00], Fig. 3B).

### Subgroup analysis

To examine whether specific subgroup of patients show progressive worsening over time, patients were further stratified by genetic alterations and clinical phenotypes.

As genetic or clinical information were not available for all patients and some subgroups were rather small, linear mixed-effects models were calculated for the following genetic categories: pathogenic single mtDNA deletion (*n* = 126), pathogenic sequence variants in mt-tRNA genes (*n* = 110), other mtDNA single nucleotide variants (SNVs) (*n* = 48), mtDNA maintenance disorders due to nDNA mutations (*n* = 95), and pathogenic sequence variants in mtDNA-encoded complex I genes (*n* = 36) and for the following clinical categories: ADOA/LHON (*n* = 71), CPEO/CPEO plus/KSS (*n* = 247), MELAS/MERRF/MIDD (*n* = 108), SANDO/MIRAS/SCAE (*n* = 33), and other mitochondrial syndromes (*n* = 215). The duration of follow-up for these subgroups is illustrated in Figure 4A and 4B.

**Figure 4:**
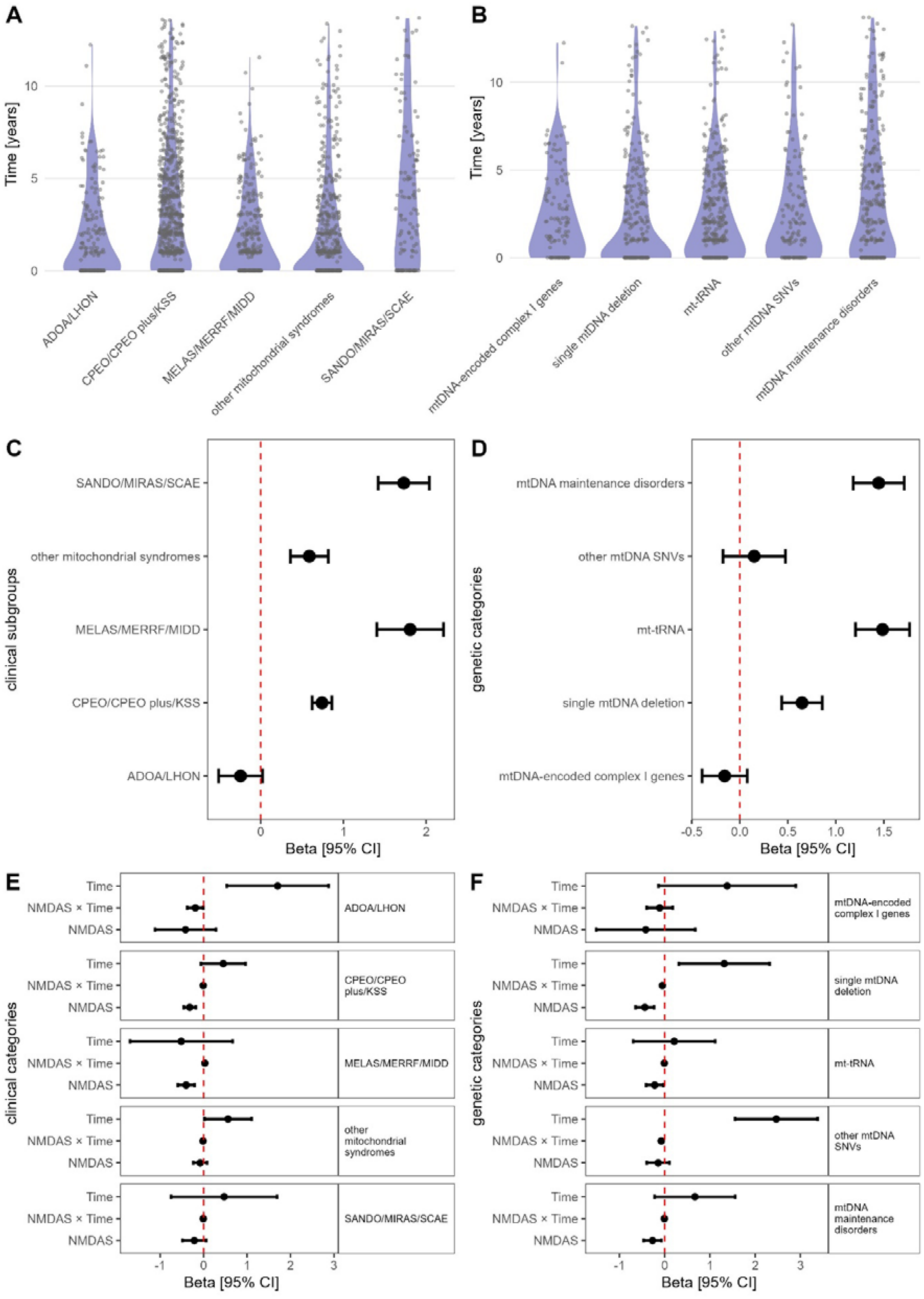
Durations of follow up and subgroup analysis. A: Violin plots illustrate the distribution of visit times by clinical categories. Each dot represents one visit. B: Violin plots illustrate the distribution of visit times by genetic subgroups. Each dot represents one visit. C: Forrest plot demonstrates changes in NMDAS over time in clinical categories. D: Forrest plot demonstrates changes in NDMAS over time in genetic subgroups. E: Forrest plots show changes in SST and association with disease severity (NMDAS) over time in clinical subgroups. F: Forrest plots show changes in SST and association with disease severity (NMDAS) over time in genetic subgroups.

Analyses of NMDAS trajectories across clinical and genetic subgroups indicated stable disease severity in patients with unspecified mtDNA SNVs, in patients with alterations in mtDNA-encoded complex I genes, and with a LHON/ADOA phenotype. In contrast, all other groups showed an increase in NMDAS scores, reflecting continued clinical deterioration across the observation period (M1: for model outputs see SITable 5, Fig. 4C, D).

We used the same model as for the overall patient population, including disease severity, time, and their interaction (M3), to assess subgroup-specific trajectories in processing speed. For most subgroups, processing speed did not change over time. However, in the subgroup of patients with pathogenic single mtDNA deletions, unspecified mtDNA SNVs, patients with a LHON/ADOA phenotype, and other mitochondrial syndromes processing speed increased over time. Notably, the effect of time was modulated by disease severity for patients with pathogenic single mtDNA deletions, unspecified mtDNA SNVs, and ADOA/LHON phenotype, indicating a reduced increase in SST scores over time at higher disease severity (i.e., relevant Time × NMDAS interaction). In addition, patients with pathogenic single mtDNA deletions also showed a baseline association of disease severity and processing speed. For most other subgroups, higher disease severity (NMDAS sum score) was associated with slower processing speed (lower SST score) as a baseline effect with no change in the association over time (i.e., no relevant interaction of time and disease severity; pathogenic mtDNA SNVs in tRNA genes, mtDNA maintenance disorders, CPEO/CPEO plus/KSS phenotypes, and MIDD/MELAS/MERRF phenotypes). Crucially, for the subgroup of patients with a SANDO/MIRAS/SCAE phenotype, other mitochondrial syndromes or with alterations in mtDNA-encoded complex I genes no association of disease severity and processing speed was observed (M3: for model output see SITable 6 Fig. 4E, F).

### Control analysis

To examine whether the association between disease severity and processing speed differed by sex, we fitted an additional model. The model included sex as a binary variable, disease severity (NMDAS sum score), and Time (follow-up-time in years) as well as their respective interactions. There were no sex differences in the association between disease severity and processing speed, either at baseline or in the three-way interaction with time (M4: for model output see SITable 7).

## Discussion

While mitochondrial diseases have often been associated with cognitive dysfunction, large-scale studies on longitudinal changes over time and the relationships with disease severity remain scarce. Consequently, we systematically analysed data on cognitive functioning and disease severity from 721 clinically and genetically well characterised patients from the German mitoREGISTRY. Most subgroups demonstrated an increase in disease severity over time and an association of disease severity with processing speed, yet no change in processing speed over time. Interestingly, patients with pathogenic single mtDNA deletions, unspecified mtDNA SNVs, and patients with a LHON or ADOA phenotype demonstrated an increase in processing speed over time, that was modulated by disease severity and potentially related to practice effects. Notably, patients with SANDO, MIRAS, and SCAE demonstrated no relevant association of processing speed and disease severity despite low cognitive values at baseline and an increase in disease severity over time. Our results may serve to inform future clinical trials.

Few studies have systematically evaluated cognition over time in mitochondrial diseases. Moore et al. (2019) found no short-term cognitive decline over an 18-month follow-up in 49 patients with m.3243A>G or m.8344A>G pathogenic sequence variants in *MT-TL1* and *MT-TK*, respectively, although they reported a significant discrepancy between estimated premorbid and current IQ (mean decline ≈ 8 IQ points), consistent with cumulative, long-term disease effects. Notably, disease severity measured using the NMDAS remained stable over the observed time period. A longitudinal study by Majamaa-Voltti et al. (2006) reported a non-significant decline in cognitive functioning over a time period of three years in 33 patients harbouring the m.3243A>G pathogenic sequence in *MT-TL1* despite a significant worsening in disease severity (measured using the modified ranking scale). In contrast, in a longer observation of up to 11 years (mean 4±2years), Kaufmann et al. (2011) reported a significant decline in global neuropsychological performance in 31 patients harbouring the pathogenic m.3243A>G *MT-TL1* sequence variant and being fully symptomatic for MELAS. This deterioration paralleled increasing disease severity (decline in Columbia Neurological Score). Crucially, patients were defined as “having evidence of focal brain involvement […] i.e., a history of stroke-like episodes or focal seizures”. Carrier relatives (either asymptomatic or not fulfilling the full picture of MELAS) demonstrated neither a decline in global neuropsychological performance nor an increase in disease severity (Kaufmann et al., 2011). Our study extends existing evidence through the use of a substantially larger, longitudinally followed cohort with standardised cognitive and clinical measures. We did observe an inverse association of disease severity and processing speed at baseline in our subgroup of patients harbouring the *MT-TK* (m.8344A>G) or *MT-TL1* (m.3271T>C, m.3243A>G) variants or demonstrating a clinical phenotype of MIDD, MELAS or MERRF. However, despite an increase in disease severity over time, we did not observe a general slowing in processing speed over time, indicating that the association of disease severity with cognitive performance reflects between-subject differences rather than progressive cognitive decline within the observed time frame.

While we did not observe a slowing in processing speed in any of the subgroups, some subgroups demonstrated an increase in processing speed over time, potentially reflecting practice effects. Notably, practice effects may offer relevant insights into cognitive functioning and have been shown to have prognostic value for subsequent cognitive performance (Duff et al., 2007). Accordingly, practice effects may indicate more favourable cognitive trajectories. Thus, patients with single mtDNA deletions (including CPEO/CPEO plus and KSS patients, see crosstabulation in SI), with unspecified mtDNA single nucleotide variants, with an ADOA/LHON phenotype, and in the group of other mitochondrial syndromes potentially exhibit more favourable cognitive trajectories over time, given the observed practice effects. However, for some of these subgroups (ADOA, LHON, unspecified mtDNA single nucleotide variants, single mtDNA deletions), a relevant interaction of time and disease severity indicates a reduced increase in SST scores over time with higher disease severity. Accordingly, future studies are needed to investigate, whether effects may be attributable to visual and oculomotor deficits as potentially the case for ADOA/LHON patients and patients with single mtDNA deletions (CPEO patients). On the other hand, patient subgroups that do not exhibit a practice effect may be more vulnerable to cognitive decline over longer trajectories. Notably, among those subgroups with no practice effect, patients with SANDO, MIRAS, and SCAE demonstrated no relevant association of disease severity with processing speed, but a relevant increase in disease severity over time and a slow processing speed at baseline. Given upcoming therapies in *POLG*-related disorders (Pekeles et al., 2024), the missing association may inform future clinical trials to carefully monitor cognitive deficits that potentially evolve independent of overall disease progression. Recent studies have highlighted relevant sex differences in mitochondria’s capacity to react to stress and injury (Demarest and McCarthy, 2015; Ventura-Clapier et al., 2017). Interestingly, despite relevant sex differences in the trajectories of disease severity, we did not observe relevant differences in processing speed. Since the association between disease severity and processing speed did not differ between male and female patients, we conclude that factors such as generally higher processing speed performance in female patients (Roivainen et al., 2021) may contribute to these findings.

Despite the strengths of a large patient cohort, a systematic approach, and an extended observation period, our study has several limitations. First, it remains uncertain to what extent missing cognitive data reflect exclusion of patients unable to complete testing, including those with profound visual deficits (e.g., LHON patients). Future studies should combine neuropsychological and clinical data (e.g., on visual and oculomotor function, stroke like episodes, and epileptic seizures) in order to determine the potential impact of dysfunctions and focal brain lesions on test performance. Second, the SST used in this study captured only a limited span of cognitive abilities and thus reflect only one aspect of cognition in mitochondrial diseases. Processing speed is a well-established upstream cognitive function, underpinning higher-order processes such as reasoning, memory, and executive control, and is frequently reported as an indicator of global cognitive performance (Kail and Salthouse, 1994; Li et al., 2024). In addition, its particular vulnerability in mitochondrial diseases has been demonstrated in previous studies (Bosbach et al., 2003; Inczedy-Farkas et al., 2014; Moore et al., 2020, 2019). However, our results should be complemented by broader neuropsychological assessments in future studies. Third, it should be noted that the cognitive scores used in this study, i.e., the SST and MWT-B, form a part of the overall NMDAS assessment (Schaefer et al., 2006), introducing a degree of internal redundancy between measures. However, the SST score represents only a minor component of the total NMDAS score; thus, the observed dependencies of processing speed on disease severity is most likely not solely attributable to this overlap.

The present study advances our understanding of cognitive trajectories in mitochondrial diseases by addressing a major gap in longitudinal, large-scale evidence. Our findings extend previous research by demonstrating subgroup specific cognitive trajectories and associations of disease severity and processing speed as an established indicator of global cognitive performance. The study contributes one of the most comprehensive longitudinal characterisations of cognitive function in adult mitochondrial diseases to date and may inform the design of future clinical trials addressing cognitive functioning in these disorders.

## Data availability

The data supporting the findings of this study are available from the corresponding author upon reasonable request.

## Data Availability

All data produced in the present study are available upon reasonable request to the authors.

## Acknowledgement

We thank Ilka Bungart and Iliana Johannes for help with data acquisition.

## Author contributions

LK & CK conceived the method. LK performed the data analysis and CW and JN contributed to analyses. LK, CW & CK wrote the manuscript. All authors contributed to the interpretation of findings, provided critical revision of the manuscript for important intellectual content and approved the final version for publication.

## mitoNET Consortium

apart from the authors in the byline, collaborators in the mitoNET Consortium are: Luisa Semmler, Jürgen-Christoph von Kleist-Retzow, Anke Schumann, Ulrich Pfeifer.

