## supplements for "Cognitive functioning in mitochondrial diseases of adulthood – prevalence and natural history data from the German mitoREGISTRY"

Venusberg-Campus 1, 53127 Bonn, Germany

**SITable 1: Subcategories of Other mitochondrial syndromes (N = 215)**

| Clinical syndromes included | n |
| --- | --- |
| Alpers Syndrome | 1 |
| Hepatocerebral Syndrome (not Alpers) | 1 |
| Isolated mitochondrial cardiomyopathy | 1 |
| Encephalopathy | 2 |
| Maternally inherited deafness | 1 |
| Myoclonic Epilepsy Myopathy Sensory Ataxia (MEMSA) | 1 |
| Maternally inherited myopathy with cardiac involvement (MiMyCa) | 1 |
| Other mono-organ disorder | 1 |
| Other mitochondrial multisystem disorder | 10 |
| Unspecified mitochondrial disorder | 44 |
| Other mitochondrial optic neuropathy (MON) | 11 |
| Other Primary Mitochondrial Myopathies (PMM) | 15 |
| Other, no further specification | 5 |
| Mitochondrial Myopathy without PEO (MiMY) | 121 |

### SITable 2: Cross-tabulation of genetic changes and clinical phenotype

| | genetic changes (groups) | | | | | | | | Total |
|---|---|---|---|---|---|---|---|---|---|
| | **1** | **2** | **3** | **4** | **5** | **6** | **7** | None | |
| ADOA/LHON | 15 | 1 | 4 | 0 | 0 | 36 | 0 | 15 | 71 |
| CPEO/CPEO plus/KSS | 30 | 1 | 8 | 0 | 10 | 0 | 121 | 77 | 247 |
| Encephalomyopathy | 0 | 1 | 1 | 0 | 7 | 0 | 0 | 4 | 13 |
| Leigh Syndrome | 0 | 3 | 2 | 0 | 0 | 0 | 0 | 2 | 7 |
| MELAS/MERRF/MIDD | 0 | 0 | 7 | 0 | 85 | 0 | 0 | 16 | 108 |
| MNGIE | 8 | 0 | 0 | 0 | 0 | 0 | 0 | 2 | 10 |
| NARP | 0 | 0 | 3 | 8 | 0 | 0 | 0 | 3 | 14 |
| SANDO/MIRAS/SCAE | 28 | 0 | 0 | 0 | 0 | 0 | 0 | 5 | 33 |
| other mitochondrial syndromes | 14 | 8 | 23 | 1 | 8 | 0 | 5 | 156 | 215 |
| Total | 95 | 14 | 48 | 9 | 110 | 36 | 126 | | |

Note; 1: mtDNA maintenance disorders (pathogenic nuclear DNA alterations), 2: complex deficiencies/ assembly factors, other protein biosynthesis affecting genes or enzymes (pathogenic nuclear DNA alterations), 3: other pathogenic mtDNA single nucleotide variants (SNVs), 4: pathogenic mtDNA SNVs (ATP6 genes), 5: pathogenic mtDNA SNVs (tRNA genes), 6: pathogenic mtDNA SNVs (mtDNA-encoded complex I genes), 7: pathogenic single mtDNA deletion

### SITable 3: T-test: Difference in IQ between male and female:

| **Genetic group** | p | Median (female) | Median (male) | IQR (female) | IQR (male) |
| --- | --- | --- | --- | --- | --- |
| mtDNA maintenance disorders | 0.35 | 103.36 | 100.60 | 14.36 | 13.34 |
| complex deficiencies, assembly factors, other protein biosynthes affecting genes | 0.44 | 88.25 | 94.17 | 12.84 | 5.49 |
| other mtDNA SNVs | 0.10 | 107.54 | 100.94 | 14.51 | 10.85 |
| mt-tRNA | 0.24 | 105.21 | 101.84 | 14.43 | 13.55 |
| mtDNA-encoded complex I genes | 0.39 | 109.00 | 102.53 | 17.38 | 11.08 |
| single mtDNA deletion | 0.54 | 110.07 | 108.35 | 15.02 | 14.66 |
| **Clinical phenotype** | | | | | |
| ADOA/LHON | 0.29 | 107.24 | 103.15 | 13.36 | 12.53 |
| CPEO/CPEO plus/KSS | 0.60 | 108.53 | 107.45 | 15.27 | 15.90 |
| Encephalomyopathy | 0.29 | 110.17 | 100.60 | 13.32 | 14.29 |
| MELAS/MERRF/MIDD | 0.54 | 104.51 | 102.60 | 15.13 | 15.01 |
| MNGIE | 0.33 | 90.00 | 97.67 | 7.07 | 9.33 |
| NARP | 0.43 | 99.00 | 107.67 | 15.59 | 14.84 |
| SANDO/MIRAS/SCAE | 0.17 | 105.57 | 100.38 | 8.87 | 11.15 |
| other mitochondrial syndromes | 0.70 | 107.03 | 106.20 | 15.42 | 15.44 |

**SITable 4 – dependent variable SST (% correct)**

| Model | Term | Beta | SE | CI_Lower | CI_Upper |
| --- | --- | ---: | ---: | ---: | ---: |
| M2 | Female | 0.88 | 1.36 | -1.79 | 3.55 |
| M2 | Time | 0.20 | 0.12 | -0.03 | 0.43 |
| M2 | Female × Time | -0.29 | 0.15 | -0.59 | 0.01 |

### SITable 5 – dependent variable NMDAS (sum score)

| var | Term | Beta | SE | CI_Lower | CI_Upper |
| --- | --- | --- | --- | --- | --- |
| mtDNA maintenance disorders | Time | 1.45 | 0.14 | 1.18 | 1.72 |
| single mtDNA deletion | Time | 0.65 | 0.11 | 0.44 | 0.86 |
| mt-tRNA | Time | 1.49 | 0.14 | 1.20 | 1.77 |
| other mtDNA SNVs | Time | 0.15 | 0.17 | -0.18 | 0.48 |
| mtDNA-encoded complex I genes | Time | -0.16 | 0.12 | -0.40 | 0.08 |
| ADOA/Lhon | Time | -0.24 | 0.14 | -0.51 | 0.03 |
| CPEO/CPEO plus/KSS | Time | 0.74 | 0.06 | 0.62 | 0.86 |
| MELAS/MERRF/MIDD | Time | 1.81 | 0.21 | 1.40 | 2.21 |
| SANDOMIRAS/SCAE | Time | 1.73 | 0.16 | 1.42 | 2.04 |
| other mitochondrial syndromes | Time | 0.59 | 0.12 | 0.36 | 0.82 |

### SITable 6 – dependent variable SST (% correct)

| var | Term | Beta | SE | CI_Lower | CI_Upper |
| --- | --- | --- | --- | --- | --- |
| single mtDNA deletion | NMDAS | -0.44 | 0.10 | -0.64 | -0.23 |
| single mtDNA deletion | Time | 1.32 | 0.51 | 0.31 | 2.33 |
| single mtDNA deletion | NMDAS × Time | -0.05 | 0.02 | -0.09 | -0.01 |
| mt-tRNA | NMDAS | -0.22 | 0.10 | -0.41 | -0.03 |
| mt-tRNA | Time | 0.21 | 0.46 | -0.70 | 1.12 |
| mt-tRNA | NMDAS × Time | -0.01 | 0.02 | -0.04 | 0.02 |
| other mtDNA SNVs | NMDAS | -0.14 | 0.13 | -0.40 | 0.11 |
| other mtDNA SNVs | Time | 2.47 | 0.47 | 1.54 | 3.39 |
| other mtDNA SNVs | NMDAS × Time | -0.07 | 0.02 | -0.11 | -0.04 |
| mtDNA maintenance disorders | NMDAS | -0.27 | 0.10 | -0.47 | -0.07 |
| mtDNA maintenance disorders | Time | 0.67 | 0.45 | -0.23 | 1.57 |
| mtDNA maintenance disorders | NMDAS × Time | -0.01 | 0.01 | -0.04 | 0.02 |
| mtDNA-encoded complex I genes | NMDAS | -0.42 | 0.56 | -1.54 | 0.70 |
| mtDNA-encoded complex I genes | Time | 1.38 | 0.77 | -0.18 | 2.94 |
| mtDNA-encoded complex I genes | NMDAS × Time | -0.11 | 0.15 | -0.40 | 0.18 |
| ADOA/LHON | NMDAS | -0.42 | 0.36 | -1.13 | 0.29 |
| ADOA/LHON | Time | 1.70 | 0.60 | 0.50 | 2.91 |
| ADOA/LHON | NMDAS × Time | -0.19 | 0.09 | -0.38 | -<0.01 |
| CPEO/CPEO plus/KSS | NMDAS | -0.32 | 0.07 | -0.46 | -0.18 |
| CPEO/CPEO plus/KSS | Time | 0.45 | 0.26 | -0.06 | 0.97 |
| CPEO/CPEO plus/KSS | NMDAS × Time | -0.01 | 0.01 | -0.03 | 0.01 |
| MELAS/MERRF/MIDD | NMDAS | -0.40 | 0.10 | -0.60 | -0.21 |
| MELAS/MERRF/MIDD | Time | -0.51 | 0.60 | -1.70 | 0.67 |

| var | Term | Beta | SE | CI_Lower | CI_Upper |
|---|---|---|---|---|---|
| MELAS/MERRF/MIDD | NMDAS × Time | 0.03 | 0.02 | -0.02 | 0.08 |
| SANDO/MIRAS/SCAE | NMDAS | -0.21 | 0.14 | -0.49 | 0.06 |
| SANDO/MIRAS/SCAE | Time | 0.47 | 0.62 | -0.77 | 1.71 |
| SANDO/MIRAS/SCAE | NMDAS × Time | -0.01 | 0.02 | -0.05 | 0.03 |
| other mitochondrial syndromes | NMDAS | -0.08 | 0.08 | -0.24 | 0.08 |
| other mitochondrial syndromes | Time | 0.56 | 0.28 | 0.02 | 1.11 |
| other mitochondrial syndromes | NMDAS × Time | -0.01 | 0.01 | -0.04 | 0.01 |

**SITable 7 – dependent variable SST (% correct)**

| Model | Term | Beta | SE | CI_Lower | CI_Upper |
| --- | --- | ---: | ---: | ---: | ---: |
| M4 | NMDAS | -0.27 | 0.06 | -0.39 | -0.15 |
| M4 | Female | 0.53 | 2.00 | -3.39 | 4.45 |
| M4 | Time | 0.77 | 0.22 | 0.33 | 1.20 |
| M4 | Female × Time | -0.56 | 0.31 | -1.17 | 0.05 |
| M4 | NMDAS × Female | 0.04 | 0.08 | -0.12 | 0.20 |
| M4 | NMDAS × Time | -0.02 | 0.01 | -0.04 | 0.00 |
| M4 | NMDAS × Female × Time | 0.02 | 0.01 | -0.01 | 0.04 |
